# Modulating Inflammation in Neuro-Trauma (MINT): Protocol for a single-site, prospective, randomized, triple-blind sham-controlled pilot trial of transcutaneous auricular vagus nerve stimulation in patients with acute moderate to severe traumatic brain injury

**DOI:** 10.64898/2026.12.09.26369894

**Authors:** Patrick Thompson, Tarik Ehsan, Grant Goodman, Samantha Lewis, Gregory Murtha, Jonathan Fisher, Alexander Papanastassiou, Michael McGinity

**Affiliations:** UT Health San Antonio

## Abstract

**Background:** Neuroinflammation and subsequent cerebral edema mark secondary brain injury that substantially impacts long-term morbidity and mortality post-traumatic brain injury (TBI). While the effects of secondary brain injury have long been documented, current pharmacological management has proven ineffective in modulating this damage. Thus, there is a need for a novel neuromodulation approach to treating secondary TBI that is safe and rapidly deployable in acute trauma care. Transcutaneous auricular vagus nerve stimulation (taVNS) provides a non-pharmacological method for lowering inflammation, cortical edema, and maintaining the blood-brain barrier (BBB) through activating endogenous neuroprotection systems. The MINT trial aims to evaluate the clinical usage of taVNS in combating acute TBI. We hypothesize that taVNS is safe, feasible, and can successfully improve neuroinflammatory and injury biomarker trajectories in patients with acute moderate-to-severe TBI.

**Materials and methods:** The primary objective of the MINT trial is to evaluate the safety and feasibility of taVNS in acute moderate-to-severe TBI patients (Glasgow Coma Scale 3-12). The secondary objectives are to 1) map trajectories of two pertinent serum biomarkers, Interleukin-6 (IL-6) for inflammation and glial fibrillary acidic protein (GFAP) for neuronal damage, 2) assess radiographic edema on routine scans, and 3) investigate short-term functional outcomes. Eligible patients are randomized 1:1 to receive 20-minute stimulation sessions of either active taVNS (20 Hz, 250 µs pulse width, 16 mA current) or sham, twice daily for up to seven consecutive days. Blood samples of 10 mL are drawn at baseline before the first session and then on post-injury days 1, 3, 5, and 7.

**Discussion:** Neuroinflammation is a central catalyst in inducing secondary tissue damage after acute TBI and exacerbating poor clinical outcomes. The MINT trial circumvents the traditional status quo of pharmacological agents, many of which have failed to significantly alleviate symptoms of secondary TBI, and utilizes a non-invasive neuromodulatory approach involving the endogenous cholinergic anti-inflammatory pathway. This pilot trial, by demonstrating the safety and feasibility of taVNS at the patient’s bedside, will set the groundwork for the operational framework and serum biomarker data for future fully-powered efficacy trials of taVNS in the intensive care environment.

Clinical Trials Registered, NCT07510074. A summary of the results will be disseminated to the ClinicalTrials.gov website once data collection is finished.

## Introduction

### Background

Traumatic brain injury (TBI) is a major cause of death and disability in the United States. According to Centers for Disease Control and Prevention surveillance data, there were approximately 214,110 TBI-related hospitalizations in 2020 and 69,473 TBI-related deaths in 2021, representing more than 586 TBI-related hospitalizations and 190 TBI-related deaths per day.^1^ TBI is a leading cause of death and disability in children and adults in the developed world, accounting for over 10 million hospitalizations and an excess of $200 billion each year on a global scale.^2^

The injury sustained in TBI can be categorized into primary and secondary brain injury. The primary, sudden injury in TBI occurs as a direct result of impact, involving widespread shearing, tearing, or stretching of axons, as well as contusions, hemorrhages, and lacerations.^2^ In the following hours to days, the secondary injury evolves as a result of neuronal and glial dysfunction, metabolic changes, neuroinflammation, cerebral edema and release of various signaling and inflammatory molecules from neuronal, glial and immune cells.^2^ This leads to a wide array of physiologic phenomena including blood-brain barrier disruption, hypoperfusion, mitochondrial dysfunction, and oxidative injury.^2^ Survivors of the initial impact cannot avoid the secondary neurologic damage, which evolves minutes to years after the primary injury and is associated with significantly increased morbidity and mortality.^2^

Neuroinflammation is one of the key drivers causing secondary brain injury after TBI, and attenuation of the inflammatory response is a potential therapeutic goal.^3^ Current therapeutic strategies focus on preventing secondary injury through early surgical intervention, multiparameter monitoring, and targeted treatment in the intensive care setting.^4^ However, neuroprotective agents to limit secondary injury or enhance repair lack clinical effectiveness.^4^ Studies show that non-selective attenuation of the inflammatory response in the early phase after TBI might be detrimental, and there is a gap in the literature regarding pharmacological trials targeting specific pathways.^3^

Despite improved supportive and rehabilitative care of TBI patients, all late phase clinical trials in TBI have yet to yield a safe and effective neuroprotective treatment.^5^ This pattern, promising preclinical and early clinical data followed by negative phase III trials, has been consistently observed across multiple neuroprotective agents tested for TBI.^6^ The failure of traditional pharmacological approaches to directly target secondary injury mechanisms highlights the need for novel therapeutic strategies that can modulate the body’s endogenous protective systems.

Traumatic brain injuries initiate a complex cascade of pathophysiological processes, including excessive inflammatory cytokine production, blood-brain barrier disruption, and neuronal cell death, collectively contributing to secondary brain injury and poor functional outcomes.^7^ Recent advances in neuroimmunology have revealed that the nervous system possesses intrinsic mechanisms to regulate systemic inflammation, modulation of which can provide an intriguing therapeutic target.^7^ The discovery of the cholinergic anti-inflammatory pathway (CAP) and its molecular effector, the α7 nicotinic acetylcholine receptor (α7nAChR), has established a scientific foundation for vagus nerve stimulation (VNS) as a potential therapeutic intervention in TBI.

Borovikova et al. demonstrated that the nervous system actively regulates immune function through efferent pathways.^8^ With electrical stimulation of the vagus nerve, efferent signals significantly attenuated the systemic inflammatory response to endotoxin in experimental animal models. This groundbreaking research revealed that vagus nerve stimulation could suppress the production of pro-inflammatory cytokines, including tumor necrosis factor (TNF), and prevent the development of shock following lipopolysaccharide exposure.^8^ The study established that the anti-inflammatory effects required intact vagal efferent signaling, as vagotomy abolished the protective effects of stimulation.

Building upon this foundation, Wang et al. identified the α7 nicotinic acetylcholine receptor as the essential molecular regulator of inflammation.^9^ They demonstrated that the α7nAChR subunit is required for cholinergic inhibition of cytokine synthesis. Using genetic knockout mice lacking the α7nAChR, the investigators showed that electrical vagus nerve stimulation reduced TNF production in wild-type mice but had no effect in α7-deficient animals, establishing α7nAChR as necessary for the anti-inflammatory pathway.^9^ Sun et al. further demonstrated that microRNA-124 mediates the cholinergic anti-inflammatory action through inhibiting the production of pro-inflammatory cytokines, showing that α7nAChR activation upregulates microRNA-124, which subsequently suppresses TNF-α post-translational modifications and interleukin-6 (IL-6) production.^10^

The therapeutic relevance of α7nAChR modulation to TBI has been directly validated through targeted receptor studies. Dash et al. provided compelling evidence that activation of α7 cholinergic nicotinic receptors reduces blood-brain barrier permeability following experimental traumatic brain injury.^11^ Using α7nAChR knockout mice, the investigators demonstrated that deletion of the α7nAChR resulted in increased plasma TNF-α and IL-1β levels accompanied by enhanced blood-brain barrier permeability following TBI. They also found that systemic administration of α7nAChR agonists and positive allosteric modulators attenuated TBI-triggered blood-brain barrier dysfunction in wild-type animals but not in α7nAChR-deficient mice, establishing a direct causal relationship between α7nAChR activation and neuroprotection.^11^ Their work also revealed that the neuroprotective effects of α7nAChR activation involve peripheral immune modulation through the spleen, indicating that a spleen-dependent peripheral anti-inflammatory mechanism mediates the neurovascular protection observed with α7nAChR activation.^11^ Utagawa et al. further demonstrated that systemic inflammation exacerbates behavioral and histopathological consequences of isolated traumatic brain injury in rats, showing that peripheral administration of IL-1β increased contusion volumes in experimental TBI, establishing that peripheral inflammatory cytokines can cross the compromised blood-brain barrier and further exacerbate neurological damage.^12^ This finding provides a strong therapeutic rationale for interventions that prevent peripheral cytokine surges through utilization of the CAP pathway via VNS.

Several studies have demonstrated the efficacy of VNS in preclinical TBI models. Lopez et al. showed that VNS decreases blood-brain barrier disruption after traumatic brain injury, demonstrating that VNS treatment significantly reduced cerebral vascular permeability and prevented post-TBI upregulation of aquaporin-4, a protein implicated in edema formation.^13^ Zhou et al. reported neuroprotective effects of VNS on TBI in explosion-model studies using rabbits, demonstrating decreased TNF-α and IL-1β levels with substantial edema reduction.^14^ Clough et al. demonstrated that cortical edema in moderate fluid percussion brain injury is attenuated by vagus nerve stimulation in rats.^15^ Smith et al. revealed that electrical stimulation of the vagus nerve enhances cognitive and motor recovery following moderate fluid percussion injury in rats.^16^

Importantly, Smith et al. demonstrated a potentially wide therapeutic window for applying this technology, showing that VNS treatment initiation at both 2 and 24 hours post-injury yielded comparable outcomes.^17^ This wide therapeutic window implies broad, feasible application of this technology as it does not have overly strict conditions to provide benefit to patients.

The neuroprotective mechanisms of VNS extend beyond acute anti-inflammatory effects. Tang et al. provided detailed mechanistic insights into VNS-mediated inflammasome regulation, showing that VNS attenuates early traumatic brain injury by regulating the NF-κB/NLRP3 signaling pathway, suppressing the expression of key pyroptotic components and reducing both inflammatory cell death and the release of damage-associated molecular patterns.^18^ Additionally, VNS alters the balance of apoptotic regulators by decreasing pro-apoptotic Bax expression and increasing anti-apoptotic Bcl-2 levels, effectively shifting the mitochondrial apoptosis threshold toward cell survival.^18^ Kang et al. demonstrated that vagus nerve stimulation combats pyroptosis and inflammation in traumatic brain injury through the orexin-A/NLRP3/caspase-1/gasdermin D signaling pathway, showing that VNS enhances orexin-A expression in cortical regions and subsequently inhibits NLRP3 inflammasome activation.^19^ Zhao et al. demonstrated that non-invasive VNS protects against cerebral ischemia/reperfusion injury and promotes microglial M2 polarization via interleukin-17A inhibition, with VNS treatment shifting microglial activation toward the anti-inflammatory M2 phenotype and contributing to the resolution of neuroinflammation and tissue repair.^20^ Neese et al. found that vagus nerve stimulation protects GABAergic neurons following traumatic brain injury in rats, demonstrating that VNS-treated animals had significantly more preserved GABAergic interneurons compared to controls.^21^

The successful translation of preclinical VNS mechanisms to critically ill neurosurgical patients has been demonstrated in the first randomized controlled trial of transauricular vagus nerve stimulation (taVNS) in subarachnoid hemorrhage. Huguenard et al. conducted a single-institution randomized controlled trial of transauricular vagus nerve stimulation for mitigation of inflammation and vasospasm in subarachnoid hemorrhage.^22^ This prospective, triple-blinded study randomized patients to receive either active taVNS or sham stimulation twice daily. The clinical trial demonstrated significant benefits across multiple endpoints. Patients receiving taVNS showed significantly reduced radiographic vasospasm compared to sham controls.^22^ Importantly, the intervention successfully modulated inflammatory biomarkers, with significant decreases in TNF-α levels observed in both plasma and cerebrospinal fluid, as well as reductions in IL-6 in plasma and cerebrospinal fluid. These biomarker changes directly validate the translation of preclinical anti-inflammatory mechanisms to human patients. Beyond biomarker modulation, the trial demonstrated clinically meaningful functional benefits, with patients who received taVNS having better discharge outcomes and significantly fewer discharges to unfavorable locations relative to controls. Crucially, the intervention proved safe with zero observed adverse events reported in the neurocritical care setting, establishing that VNS can be safely implemented in neurosurgical populations.

### Objectives

This pilot study will assess the safety and feasibility of taVNS in acute moderate to severe TBI patients admitted to the intensive care unit or step-down unit. By evaluating adverse events, protocol adherence, device tolerability, and implementation barriers, this study will determine whether taVNS can be safely and practically delivered in this vulnerable population. The exploratory measurement of IL-6 and GFAP levels will provide preliminary data on biomarker trajectories and effect size estimates to guide power calculations for future definitive trials. This pilot study represents a critical translational step to advance taVNS from preclinical TBI models and early clinical success in subarachnoid hemorrhage toward a comprehensive evaluation of its therapeutic potential in traumatic brain injury.

## Materials and methods

### Trial Design

The single-site, prospective, randomized, triple-blind, sham-controlled pilot trial assesses the safety, feasibility, and attenuating effects of taVNS in patients with acute moderate-to-severe TBI compared to standard care.^23^ Treatment and control groups are made with a 1:1 allocation. Figure 1, the SPIRIT schedule of enrollment, interventions, and assessments, and Figure 2, the study schema for the MINT randomized clinical trial, provide an overview for the trial design and timeline.^24, 25^ The unit of randomization is the individual participant, and allocation ratio is 1:1. There will be no patient or public involvement in the design, conduct, or reporting of this trial.^24^ The estimated timeline of the trial is from October 2026 to May 2027. The trial sponsor is UT Health San Antonio and the primary funder is UT

**Figure 1.**
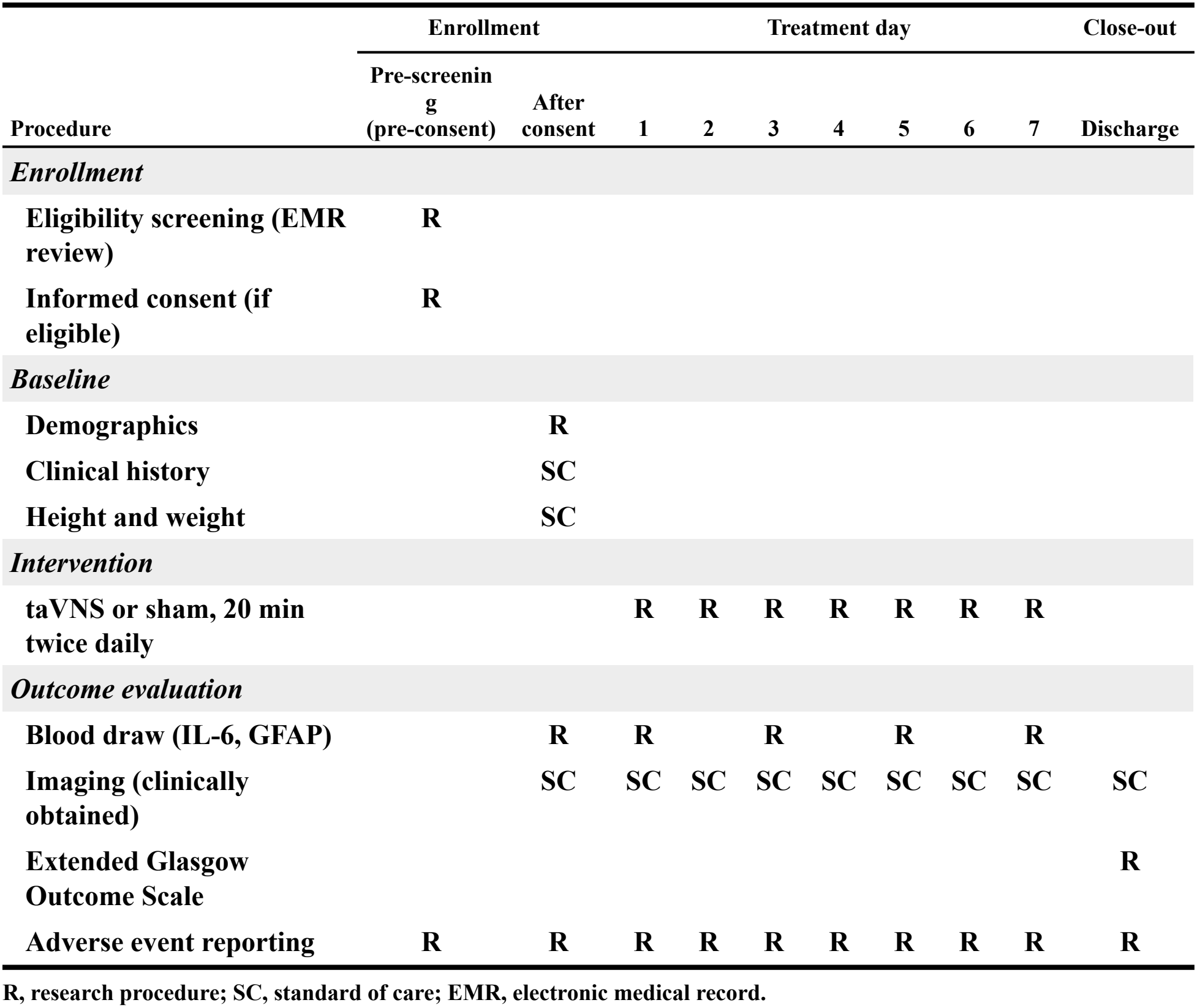
SPIRIT schedule of enrollment, interventions, and assessments.

**Figure 2.**
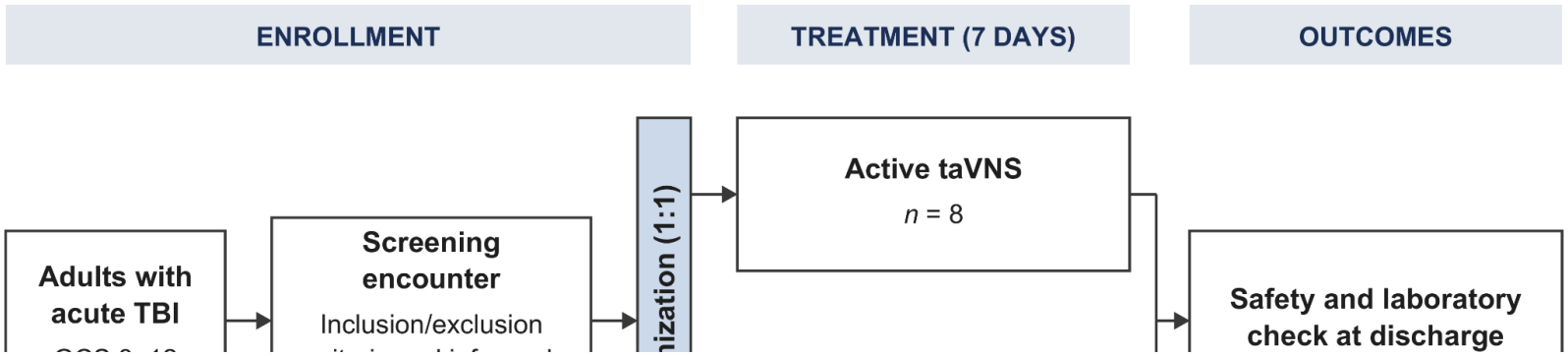
MINT study schema. GCS, Glasgow Coma Scale; GOS-E, Extended Glasgow Outcome Scale; TBI, traumatic brain injury.

Health San Antonio’s neurosurgery department. Important other individuals overseeing the trial include Maya Harper from the University Health (UH) Office for Research and Alyssa Garcia from the UT Health Institutional Review Board (IRB). Harper is the primary institutional liaison who oversees the operational clearance and agreement between the hospital network and study team. Her responsibilities include verifying the credentialing process for the medical students who perform the bedside stimulations for the patients. She ensures that the protocol complies with UT Health San Antonio’s safety, billing, and resource allocation policies.

Garcia is with the IRB of UT Health San Antonio, and she is responsible for administrative intake, ethical screening, and review of the protocol and informed consent files. She verifies that each aspect of the protocol is in compliance with established patient protection and ethical guidelines. Both individuals work independently from UT Health San Antonio’s neurosurgery department.

## Methods: Participants, interventions, and outcomes

The UT Health San Antonio institutional review board reviewed and approved this study.

### Study setting

This trial will be conducted at University Hospital, in San Antonio, Texas, United States. This is a single-site study.

### Eligibility criteria

Inclusion criteria include initial presentation Glasgow Coma Scale (GCS) score of 3-12 indicating moderate-to-severe TBI, and an expected ICU stay of greater than 48 hours.^26^ Exclusion criteria include current pregnancy, presence of an implanted electrical device such as a pacemaker, ongoing immunomodulator use such as systemic corticosteroids, active autoimmune disease, active cancer immunotherapy, active diagnosis of HIV, past medical history of symptomatic bradycardia, penetrating brain injuries, current incarceration status, active trauma or laceration to the left ear, and clinical team assessment indicating a formal prognosis of imminent risk of death or documentation of decision to withdraw life-sustaining procedures.^27, 28^

### Interventions

Active intervention consists of non-invasive electrical neuromodulation of the auricular branch of the vagus nerve through the Parasym device connected to the ear electrode. Pre-programmed parameters include pulse width, stimulation frequency, and intensity. Comparator (sham stimulation) consists of inactive sham stimulation identical in appearance to taVNS device with same ear electrode configuration but instead inducing a transient non-therapeutic current that tapers to no current being delivered at all.

The intervention and comparator will be administered by trained personnel at the patient’s bedside who will physically apply the electrode to the participant’s left tragus of the ear to optimize skin contact, as the tragus is innervated by the auricular branch of the vagus nerve.^29^ The stimulation sessions for both groups are administered twice daily, once in morning and once in evening, for seven consecutive days. Each session is twenty minutes in duration. The total study duration is estimated to be between ten to twelve months and will conclude after the seventh day of the last patient’s enrollment into the trial.

The stimulation will have standardized parameters (20 Hz, 250 μs pulse width, current at 16 mA), but the intensity can be titrated at the start of the session to the maximally comfortable threshold as tolerable by the patient.

Part of the training for the study personnel involves proficiency in operating the Parasym taVNS device. The manufacturer’s technical instruction manual is paramount in ensuring correct programming and operation. Regarding the stimulation sessions themselves, the study personnel will be utilizing physical standardized paper study worksheets and bedside logs to document vital aspects of each session, including parameters, intensity, and physiological metrics.

The intervention and sham groups will both receive usual, standard clinical care in line with institutional neurocritical care protocols for moderate-to-severe TBI.^25, 30^

All participants will receive standard-of-care TBI management per treating teams. Concomitant medications will be recorded from the EMR, including sedatives, antiepileptics, osmotic agents, and antibiotics. Systemic corticosteroids are an exclusion criterion; any participant receiving corticosteroids will be withdrawn from the study.^31^

Medications will be documented as potential confounders for exploratory biomarker analyses but will not be restricted or modified for research purposes.

### Criteria for discontinuation of trial

If a participant experiences an adverse event (AE) that indicates an unacceptable safety risk as determined by the clinical team, they will discontinue their involvement early. Alternatively, if a participant or legally authorized representative (LAR) explicitly requests withdrawal at any time, the withdrawal will occur without penalty or loss of ongoing medical care. Worsening disease and clinical deterioration as determined by the treating neurointensivist or neurosurgeon are also qualifying criteria for discontinuation if the physician concludes continuation of the stimulations conflicts with life-saving interventions. Finally, device malfunction warrants discontinuation due to the loss of safe, accurate, and measured taVNS stimulation/sham stimulation delivery.

### Definition and assessment of harms

The safety of taVNS will be assessed through systematic monitoring of adverse events throughout the study period. This includes documentation of the incidence and severity of all adverse events (AEs) related to taVNS during the treatment period and follow-up, as well as any serious adverse events (SAEs) that occur. Device-related complications will be specifically tracked, including skin irritation, pain at the application site, or discomfort requiring discontinuation of treatment. For each session, study staff will document date/time, duration, vital signs at start/mid/end points, tolerance assessment, any adverse events, and reasons for interruption or early discontinuation. Clinical care always takes priority; sessions may be interrupted, postponed, or cancelled as clinically indicated, with detailed documentation of reasons.

All AEs will be monitored from the time of informed consent through study completion (Day 7 or hospital discharge, whichever occurs first). Study personnel will conduct daily review of the medical record and communicate with clinical teams to identify any AEs. Participants or family members will also be encouraged to report any concerns related to the study intervention. Adverse events will be graded for severity (mild, moderate, severe) and assessed for relationship to the study intervention (definite, probable, possible, unlikely, unrelated) by a clinician with appropriate expertise in traumatic brain injury.

The Principal Investigator and study coordinator will conduct ongoing monitoring to ensure participant safety, protocol compliance, and data accuracy.

Safety monitoring will include:

- Real-time monitoring during each taVNS session, with vital signs documented and authority to discontinue stimulation for safety concerns
- Daily review of adverse events during active enrollment
- Periodic verification of consent documentation and comparison of source data to database entries
- Review of protocol deviations with corrective actions implemented as needed

The PI will be notified immediately of any serious or unexpected adverse events and will determine whether protocol modifications or enrollment suspension are warranted. All safety concerns will be reported to the IRB per institutional requirements.

During the protocol, we will draw blood.

<u>Risks and side effects related to blood sampling</u>:

Likely and not serious (20-30 subjects out of 100):

- Bruising at the site of the blood draw

Less likely and not serious (5-10 subjects out of 100):

- Feeling faint, dizzy, or lightheaded
- Low iron (may cause iron deficient anemia) if you are donating blood frequently
- Infection may occur

Rare and serious:

- The area where the IV is inserted can become infected or nerves may be damaged, inducing long-lasting abnormal sensations (paresthesia), impaired sensation of touch, and/or persistent pain.

All reasonable steps will be taken to avoid these things from happening. The participant should tell the study doctor if they notice any of these symptoms. The total amount of blood that will be taken for the whole study is approximately 50 mL (3.38 tablespoons)

<u>Risks associated with vagus nerve stimulation</u>:

Likely and not serious (20-30 subjects out of 100):

- Ear pain or discomfort at stimulation site: The most frequently reported adverse event across taVNS studies.^27^ Typically mild and transient, resolving during or shortly after stimulation sessions.

Less likely and not serious (5-10 subjects out of 100):

- Tingling or paresthesia: Common local sensory effects at the auricular stimulation site, generally mild and self-limiting.
- Skin irritation or redness: Rare occurrence of localized skin reactions at electrode placement sites, typically mild and resolving without intervention.
- Headache: Frequently reported across studies, typically mild to moderate in severity and transient (resolving within hours)
- Dizziness: Infrequently reported; pooled data show low incidence rates with no increased risk compared to control conditions.
- Nausea: Rare occurrence, typically mild when reported.^27^ Rare and Serious (less than 1 subject out of 100)
- Symptomatic bradycardia. This side effect has not been reported in the literature to date, and is unlikely as the right vagus nerve predominantly innervates the sinoatrial node in the heart. However, as the vagus nerve does have outflow to the SA node for controlling heart rate, it is worthwhile to acknowledge the theoretical potential for this side effect.^27, 28^

### Sample size

The target sample size of 16 participants is based on practical and logistical considerations appropriate for a pilot feasibility study. The sample size is constrained primarily by laboratory throughput for biomarker analyses, including available ELISA plate capacity required to process IL-6 and GFAP samples collected at multiple timepoints. The planned enrollment is therefore sufficient to assess feasibility while remaining within the operational constraints of biomarker assay capacity.

For pilot studies focused on feasibility and safety, formal power calculations are not typically performed because the study is not intended to test efficacy hypotheses. The proposed sample size of 16 participants is consistent with recommendations in the pilot-study literature, which generally suggest that approximately 12–35 participants are adequate to evaluate feasibility outcomes and obtain preliminary estimates of outcome variability. A sample of this size will allow us to characterize key feasibility measures (e.g., recruitment rate, protocol adherence, and completion rate) with reasonable precision, while also providing initial estimates of biomarker variability to inform power calculations and study design for future definitive trials.

The anticipated accrual rate of 2–3 participants per month over a 10-12-month recruitment period is based on historical admission patterns from our neuroscience ICU and step-down units. With an estimated screening-to-enrollment ratio of approximately 3:1, we anticipate screening 40–50 patients to achieve our target sample size. The total study duration, including recruitment period, intervention period, and follow-up assessments, is estimated at approximately 12 months.

### Recruitment

Potential participants will be identified through daily screening of patients brought to the trauma bay or emergency department. Initial screening will be conducted by neurosurgery team members who are evaluating the patients. For ICU admissions who meet study criteria, ICU staff will be able to perform screening as well. Once the initial screen has been conducted, hospital staff (Neurosurgery or ICU team) will contact study coordinators. The study coordinators will completely review all inclusion and exclusion criteria, deem appropriateness for the trial, and if appropriate, will then perform consent of patient or speak to an appropriate representative. Given that most participants will lack decision-making capacity due to acute brain injury, consent will typically be obtained from legally authorized representatives (LARs). For participants who regain capacity during the study, their informed consent will be obtained to continue participation.

## Methods: Assignment of interventions

### Randomization and allocation concealment

Participants will be randomized 1:1 to active taVNS or sham stimulation after informed consent and baseline assessments. Computer-generated randomization will be stratified by injury severity (moderate TBI: GCS 9-12; severe TBI: GCS 3-8).^30, 32^ Allocation will be concealed until the point of assignment.^24, 25^

This is a triple-blind study. Participants (when cognitively able), outcome assessors, clinical care teams, and laboratory personnel will remain blinded to treatment assignment. Unblinded study personnel will program devices according to randomization but will not participate in outcome assessments. The sham device delivers brief initial stimulation followed by no stimulation, appearing identical to active stimulation to maintain blinding.

Randomization errors or unintentional unblinding will be documented and reported to the PI immediately for assessment and determination of appropriate corrective actions.

### Implementation

The random allocation sequence will be accessible only to the unblinded study personnel who program the Parasym devices. As for the study coordinators who are evaluating the patients and analyzing data, they will not have access to the allocation sequence. Study coordinators are responsible for enrolling participants through careful review of inclusion and exclusion criteria, verification of participant eligibility, and implementation of the informed consent process. The unblinded study personnel, who will program the taVNS devices according to the automated assignment software, will assign the participants to their respective interventions.The personnel enrolling and assigning participants will have no access to the random allocation sequence. The random allocation list will be stored in the centralized REDCap database. The list due to being entirely digital cannot be accessed by the personnel who screen and enroll the participants.

### Blinding

The trial will use a triple-blind design. The participants will be blinded to whether they receive active or sham stimulation. The regular care providers and staff will be fully blinded, including those who assess clinical outcomes such as Glasgow Outcome Scale (GOS) or Extended GOS (GOS-E).^26^ The Barshop laboratory personnel assessing serum biomarkers through ELISA assays will also be fully blinded. The data analysts examining feasibility and safety will be blinded to treatment groups.

The blinding mechanism is an active sham-control design wherein the only unblinded study personnel will be those who are not involved in outcome assessment and solely program the Parasym neuromodulation devices according to the electronic randomization assignments for participants. The interventions, active and sham, are completely identical in appearance to the participants, care team, and outcome assessors. The electrode clip and left tragus location are identical, as well as the 20-minute duration and the sensation of stimulation. To reduce risk of accidental unblinding, the randomized allocation sequence on REDCap will not be accessible to the study coordinators, assessors, or care team.

During acute TBI management, unblinding may be permissible if a participant experiences a sudden adverse event such as bradycardia less than sixty bpm and the supervising physician determines that information such as current vagal stimulation is pertinent to determining the optimal treatment plan for the patient.

Regarding revealing a participant’s allocated intervention, authorized personnel will log into REDCap, with the date, time, and clinical rationale being documented and reported to both the principal investigator and IRB, and reveal the participant’s assignment.

## Methods: Data collection, management, and analysis

### Data collection methods

The serum biomarkers will be assessed by laboratory personnel at the Barshop Institute for Longevity and Aging Studies. Clinical outcomes will be assessed by clinical care team members while a physician will grade TBI severity and adverse events, as well as GOS-E.

The clinical study staff and coordinators will collect data. Mode of data collection will be manual at the bedside while participants undergo the intervention, and the information will be promptly entered into the REDCap system.

There are several data collection instruments for the various parameters to be analyzed. Clinical safety monitoring is done through standard ICU equipment to note vital signs (heart rate, blood pressure, respiratory rate, O2 saturation). Neurological monitoring is done through GCS score, and intracranial pressure (ICP) monitoring.^30, 32^ Concentrations of biomarkers IL-6 and GFAP will be analyzed through commercially available ELISA kits from Thermo Fisher. Functional outcome will be done through GOS-E administered at the conclusion of participant’s hospital stay. Finally the device tolerability will be assessed at each taVNS session, mid-session and whenever the participants requests, with a 0-10 numeric scale (0 = no discomfort and 10 = worst discomfort imaginable).

In promoting quality of data collection, all personnel administering taVNS will undergo standardized training regarding device operation, safety, and standard operating procedures, with observed practice sessions prior to independent data collection. Adherence to stimulation parameters and session completion will be documented for each session. PI will conduct periodic audits of intervention delivery to ensure protocol fidelity (target 10% of sessions).

Data collection forms can be accessed as hard copies of study visit worksheets and case report forms (CRFs).

Participant retention and follow-up focus on daily compliance within the inpatient units. Study coordinators maintain regular communication with the neurosurgery, ICU, and trauma clinical teams, and they utilize flexible scheduling windows, 2 hours for stimulations and 4 hours for blood draws, to minimize interference with necessary clinical care and family visits.

If a participant discontinues their involvement or deviates from intervention protocols, the study team will note specific reasons for stopping. If the next assessment falls within two weeks of the discontinuation date, those assessments are immediately administered; if greater than two weeks, assessment proceeds as scheduled.

In the case of stimulation sessions that are completed, interrupted, shortened, or omitted, study personnel will document the exact start/stop times and detail the reasons for any incomplete or missed sessions.

Reasons for discontinuation will be differentiated between intervention intolerance or adverse events vs. logistical dropout reasons. Regarding non-retention, if a participant or their legally authorized representative (LAR) makes the decision to withdraw from the study, or if the investigator decides to discontinue the participant, the reason will be recorded on the respective CRF.

The REDCap database will be the main receptacle for clinical data and laboratory results. Automatic range checks and internal quality checks will be built into the data system to identify values that may be inconsistent. Information on hard-copy source documents and worksheets from the bedside will be entered into the system manually and completeness will be ensured through inspections done by the PI. Regarding data security, participant privacy is protected in accordance with the Health Insurance Portability and Accountability Act (HIPAA), meaning participants or their LARs are required to explicitly provide HIPAA authorization for record access.^35^ Data storage is on REDCap. Study documents and records are retained for a minimum of two years post-study completion. Record retention complies with UT Health San Antonio Records Retention Schedule Handbook of Operating Procedures 7.10.1.

### Statistical methods

Given the pilot nature of this study, analyses will focus on descriptive and feasibility-oriented outcomes rather than formal hypothesis testing. Categorical variables will be summarized using frequencies and percentages. Continuous variables will be summarized using means and standard deviations when distributions appear approximately normal, and medians with interquartile ranges (IQR) when distributions are skewed. Ranges will be reported where informative.

For feasibility outcomes, proportions (e.g., recruitment rate, adherence, completion rate) will be calculated with 95% confidence intervals using the Wilson score method, which provides more accurate interval estimation with small samples. Safety data will be summarized descriptively, with adverse events presented as counts and percentages, and continuous parameters (e.g., vital signs) summarized using measures of central tendency and dispersion.

No formal inferential statistical testing will be conducted for the primary feasibility or safety outcomes. Any exploratory comparisons, such as preliminary evaluation of biomarker trends, will be clearly identified as hypothesis-generating, not confirmatory. No adjustments for multiplicity will be applied. Normality of continuous variables will be evaluated visually using histograms and Q–Q plots. Given the small sample size, no assumptions of normality will be made, and non-parametric approaches (e.g., rank-based methods) will be considered for any exploratory comparisons. Exploratory tests, if performed, will be two-tailed with a nominal significance level of p < 0.05, but results will be interpreted cautiously and without inferential claims.

Missing data will be summarized descriptively; no imputation procedures are planned. Biomarker data (IL-6 and GFAP) will be summarized over time using descriptive statistics and visualization (e.g., spaghetti plots, boxplots) to evaluate feasibility of collection and characterize variability for future power calculations.

All analyses will be performed using R (version 4.3.2) or SPSS (version 29.0.2.0).^36.37^

#### Safety Endpoints

Safety will be assessed using comprehensive descriptive summaries of all adverse events (AEs). The number and percentage of participants experiencing any AE, device-related AEs, and serious AEs will be tabulated. Events will be categorized by type, severity (mild, moderate, severe), and relationship to the intervention (definite, probable, possible, unlikely, unrelated), using standardized definitions.

Vital sign parameters (heart rate and blood pressure) will be summarized as mean changes from pre-session to post-session values, with standard deviations, and individual participant trajectories will be depicted graphically. Glasgow Coma Scale (GCS) scores will be summarized descriptively at all scheduled assessment timepoints.

#### Feasibility Endpoints

Feasibility will be evaluated using predefined metrics, each summarized as a proportion with 95% confidence intervals (Wilson score method):

- Recruitment feasibility: The proportion of eligible patients who provide consent (number consented / number approached). Reasons for declining participation will be summarized descriptively.
- Protocol completion rate: The proportion of enrolled participants who complete the full taVNS protocol (number completing / number enrolled).
- Protocol adherence: The proportion of scheduled taVNS sessions completed as specified (sessions completed / sessions scheduled), summarized overall and per participant.
- Device tolerability: Comfort or tolerability ratings (patient-reported when possible, or clinician-observed equivalents) will be summarized descriptively at each session. The proportion of participants discontinuing treatment due to discomfort or intolerance will be calculated.
- Implementation barriers: Barriers recorded in study logs will be coded into thematic categories and summarized using frequencies and percentages.
- Time burden: Device setup and administration time per session will be summarized using mean and SD, and median with IQR.

#### Exploratory Biomarker Endpoints

Changes in serum IL-6 and GFAP will be analyzed descriptively.^38, 39^ Biomarker concentrations at baseline and follow-up timepoints will be summarized using means, standard deviations, medians, IQRs, and ranges. Log-transformed values may also be summarized due to expected skewness. Individual participant trajectories will be visualized graphically to assess patterns over time and within-subject variability.

Feasibility of biomarker collection will be assessed by calculating the proportion of participants with complete biomarker data at all timepoints, with reasons for missing samples documented (e.g., inability to obtain blood draw, insufficient sample volume, assay failure).

#### Safety analyses

Safety is the primary focus of this pilot study. In addition to descriptive summaries, adverse events will be examined in relation to their temporal proximity to taVNS sessions. All serious adverse events (SAEs), unexpected events, and device-related events will include narrative summaries and standardized assessments of severity and relatedness.

Safety data will be reviewed regularly by the study team and reported to the Institutional Review Board (IRB) according to institutional and regulatory requirements.

#### Baseline Descriptive Statistics

Baseline characteristics will be summarized descriptively, including demographics (age, sex, race, ethnicity), injury characteristics (mechanism of injury, initial GCS, Injury Severity Score, intracranial hemorrhage), time from injury to enrollment, and baseline vital signs.^40^ Categorical variables will be presented as frequencies and percentages; continuous variables as means with SDs or medians with IQRs. No inferential comparisons of baseline characteristics will be performed.^23^

The safety and feasibility evaluations, the primary endpoints of the study, will follow the n=16 participants in the randomized framework who have undergone informed consent. A secondary per-protocol analysis (PPA) will be performed for exploratory biomarker trends and treatment compliance. The PPA population will consist of the participants who successfully complete at least 80% of their scheduled stimulation sessions (investigator-defined threshold) and all blood draws (baseline, day 1, day 3, day 5, and day 7). Those who drop out, deviate significantly, or cross over due to clinical circumstances will be excluded from the PPA with the reasons detailed.

#### Handling of Missing Data

Missing data for feasibility metrics are expected to be minimal. Missed sessions will have documented reasons, which will be summarized descriptively as part of feasibility evaluation. No imputation will be performed, as patterns of missingness themselves provide information relevant to feasibility.

#### Subgroup analyses

Given the small sample and pilot design, no formal subgroup analyses are planned. However, safety and feasibility outcomes will be summarized descriptively by injury severity category (moderate vs. severe TBI based on initial GCS) to identify potential trends for future hypothesis generation. These analyses will be explicitly labeled as exploratory.

## Methods: Monitoring

A data monitoring committee (DMC) is not planned for this study, as the safety review is managed natively by the internal research team instead of an external committee. Due to the small sample size of 16 and the short term, pilot nature of the feasibility study, this approach is appropriate.

### Stopping guidelines

The study may be temporarily suspended or permanently terminated at the discretion of the Principal Investigator, the sponsor/funding agency, or institutional and regulatory oversight bodies (e.g., IRB) for any of the following reasons:

- Observation of serious, unexpected, or study-related adverse events suggesting risk to participants.
- Evidence of device malfunction or safety concerns related to taVNS administration.
- Noncompliance with the approved protocol, IRB requirements, or institutional policies.
- Insufficient enrollment or inability to meet study objectives within the planned timeframe.
- Futility determined by interim review or feasibility analysis.
- Withdrawal of funding or institutional support.
- PI discretion based on clinical, ethical, or logistical considerations affecting participant safety or study integrity.
- If the study is suspended or terminated, the IRB and all relevant regulatory entities will be notified promptly, and all enrolled participants will be informed if appropriate. The reasons for suspension or termination and any corrective actions will be documented in the study record.

### Trial monitoring

As with all studies conducted at UT Health San Antonio, the PI has ultimate responsibility for ensuring protocol compliance, data accuracy/integrity and responding to recommendations that emanate from monitoring activities. Protocol compliance, data accuracy and reporting of events is further ensured by an annual audit conducted by the QA Auditor, whose audit report is shared with the PI, the research team, and will be reviewed by the UT Health San Antonio.

Each site will perform internal quality management of study conduct, data and biological specimen collection, documentation and completion. All sites will follow a common quality management plan.

Quality control (QC) procedures will be implemented as follows:

#### Informed consent

Study staff will review both the documentation of the consenting process as well as a percentage of the completed consent documents. This review will evaluate compliance with accuracy, and completeness. Feedback will be provided to the study team to ensure proper consenting procedures are followed.

#### Source documents and the electronic data

Data will be initially captured on source documents (see Data Handling and Record Keeping) and will ultimately be entered into the study database. To ensure accuracy site staff will compare a representative sample of source data against the database, targeting key data points in that review.

#### Intervention Fidelity

Consistent delivery of the study interventions will be monitored throughout the intervention phase of the study. Procedures for ensuring fidelity of intervention delivery are described in Interventionist Training and Tracking.

#### Protocol Deviations

The study team will review protocol deviations on an ongoing basis and will implement corrective actions when the quantity or nature of deviations are deemed to be at a level of concern.

Should independent monitoring become necessary, the PI will provide direct access to all study related sites, source data/documents, and reports for the purpose of monitoring and auditing by the sponsor/funding agency, and inspection by local and regulatory authorities.

### Ethics

#### Research ethics approval

The UT Health San Antonio Institutional Review Board has approved this study (code is STUDY00002468: MINT) from 4/14/26 to 4/13/27 inclusive.

#### Protocol amendments

The principal investigator has ultimate authority for protocol modifications. Amendments can also be prompted by recommendations from the institution or regulatory bodies. When a modification is warranted, the study team will redraft the protocol accordingly and update the version identifier prior to implementation. Substantive changes will be communicated to the IRB, ClinicalTrials.gov to update the public trial registry (NCT07510074), and applicable regulatory agencies.

#### Informed consent

The individuals obtaining informed consent from participants will be trained study coordinators who ensure that human subjects protections and institutional protocols are strictly followed throughout the consent process.

The first step is for the participant to read and review the IRB-approved consent form. Participants will be able to review the consent form, ask any questions they or their families may have, and keep a copy of the consent form so that they may discuss the study with trusted individuals prior to agreeing to participate.

The informed consent process is documented in the source document with the form signed before any study-specific procedures are undergone. A copy of the signed form will be given to the participant.

Information imparted to potential participants consist of a verbal explanation suited to the participant’s comprehension of the aims, procedures, and risks and their rights, and of a written consent form. The written consent form includes eight elements:^41^

1. Statement that study involves research, which includes explanation of study and duration of participation, description of subsequent procedures, and identification of experimental aspects of procedures
2. Description of reasonably foreseeable risks or discomforts participant may experience
3. Description of benefits to subject or to others that can be reasonably expected
4. Disclosure of appropriate alternative procedures or courses of treatment that may be advantageous to subject
5. Statement describing extent, if any, to which confidentiality of records identifying subject will be maintained and that notes the possibility that FDA may inspect records
6. Explanation about compensation and that medical treatment is available if injury occurs and where further information may be obtained
7. Explanation of appropriate contact for answers to pertinent questions about research and subjects’ rights, and whom to contact in event of research-related injury to subject
8. Statement that participation is voluntary, that refusal will involve no penalty or loss of benefits to which subject is otherwise entitled, and that subject may discontinue participation any time without penalty or loss of benefits to which subject is otherwise entitled

Assent will not be obtained from pediatric patients, as pediatric patients are in exclusion criteria and will not be evaluated for potential to be participants in study.

For adults who lack capacity to consent to research participation, there is a systematic process to determine capacity for consent. Given the acute nature of TBI and the critical care setting, majority of potential participants are expected to lack decision-making capacity at time of initial enrollment due to altered mental status (AMS), sedation, intubation, or cognitive impairment from injury.

#### Initial capacity assessment

at time of screening, study team conducts initial assessment of patient’s capacity to provide informed consent in consultation with treating physician and bedside nurse. Included are consciousness evaluation through GCS score, sedation level, presence of delirium or confusion, and ability to engage in meaningful verbal communication. Patients who are intubated, sedated, or demonstrate AMS will be presumed to lack decision-making capacity, and consent will be sought from their legally authorized representative (LAR). For patients appearing alert and communicative, there will be a brief capacity screening by trained study personnel, assessing patient’s ability to: (1) understand study nature and purpose, (2) understand risks and potential benefits of participation, (3) understand that participation is voluntary and can be discontinued anytime, (4) reason about presented information and communicate a consistent choice.^42, 43^ If there is uncertainty about patient’s capacity, medical team will be consulted, and consent will be sought from LAR rather than patient directly.

LAR identification hierarchy in legally defined order:

Once incapacity is documented, study personnel will identify person authorized to consent on subject’s behalf under federal regulations and Texas Health & Safety Code §313 and §241:^41, 44^

1. Court-appointed legal guardian with authority to make medical decisions
2. Medical power of attorney (MPOA) / durable power of attorney for healthcare
3. Spouse
4. Adult children (majority if more than one)
5. Parents
6. Adult siblings (majority if more than one)
7. Another adult who has a longstanding relationship with the patient and is clearly familiar with the patient’s values and preferences, as allowed by Texas law.

Only individuals meeting this legal definition will be approached for consent.

It is possible that subjects enrolled in the protocol may permanently lose the capacity to consent for themselves during this study. In the event this occurs, the subjects will remain in the study because attenuation of secondary brain injury is still a potential benefit even if the patient becomes decisionally impaired. If subjects will remain in the study, an LAR will be identified.

The PI will ensure that study investigators will identify an appropriate LAR consistent with requirements and will obtain consent from the LAR as outlined in the consent process before initiating research interventions.

Currently there are no consent provisions for future ancillary studies, but de-identified clinical data and biomarker reports may be shared with external investigators upon reasonable request for research purposes in accordance with UT Health San Antonio’s institutional review board.

#### Confidentiality

Participant privacy and confidentiality will be protected in accordance with HIPAA regulations and institutional policies. Participants or LARs will provide HIPAA authorization for study-related access to protected health information.

Study data will be entered into a secure, password-protected REDCap database. Participants will be identified by study ID numbers; a master linking log will be maintained separately in a locked, secure location with access limited to authorized study personnel.

Biospecimens will be labeled with study ID and timepoint only. Physical documents will be stored in locked cabinets in secure offices. All personnel will complete required HIPAA and human subjects protection training.

Regarding future use of stored specimens and data:

#### Biospecimens

No biospecimens will be retained after completion of this study. Blood samples will be stored temporarily at -80°C at the Barshop Institute for Longevity and Aging Studies until biomarker analyses (IL-6 and GFAP via ELISA) are completed and data verified, then destroyed per institutional biosafety protocols. No genetic testing will be performed.

#### Study Data

Study data will be retained in the secure REDCap database per institutional policy (minimum 2 years post-completion or per UT Health SA Records Retention Schedule HOP 7.10.1). After primary publication, de-identified data may be shared with other researchers upon reasonable request, in accordance with NIH data sharing policies and procedures described in the informed consent document.

### Ancillary and post-trial care

The informed consent form specifies that medical treatment is available if the participant receives a research-related injury.

## Discussion

### Rationale for current study

The convergence of multiple mechanistic pathways including α7nAChR-mediated cholinergic anti-inflammatory signaling, inflammasome modulation, blood-brain barrier preservation, anti-apoptotic effects, and microglial M2 polarization establishes VNS as a multi-modal therapeutic intervention that effectively addresses both peripheral inflammation and central nervous system injury mechanisms in traumatic brain injury. The robust preclinical evidence demonstrating VNS efficacy across diverse TBI models, combined with the potentially broad therapeutic window and the successful clinical translation in subarachnoid hemorrhage, provides compelling scientific justification for advancing VNS to clinical trials in traumatic brain injury. The safety profile demonstrated in critically ill neurosurgical patients and the ability to modulate key inflammatory biomarkers position VNS as a promising therapeutic strategy for TBI.

However, before embarking on a large-scale efficacy trial in TBI patients, it is essential to establish the safety and feasibility of implementing taVNS in the acute TBI setting. The critically injured TBI population differs from subarachnoid hemorrhage patients in terms of injury mechanisms, clinical instability, and practical challenges of device application in the intensive care environment. Additionally, while IL-6 has been studied as an inflammatory biomarker in the subarachnoid hemorrhage trial, glial acidic fibrillary protein (GFAP) represents a complementary biomarker of ongoing neuronal injury that has shown promise in TBI populations for tracking secondary brain injury and predicting long-term outcomes. Understanding the trajectory of both inflammatory (IL-6) and neuronal injury (GFAP) biomarkers in response to taVNS will provide critical preliminary data to inform the design of future efficacy trials.

## Authors’ contributions

Patrick Thompson: medical student at Long School of Medicine, UT Health San Antonio. Acted as lead student author of the protocol, comprehensively formatting the content and alignment of all technical sections. Gathered relevant literature and finalized standard operating procedures. Contact is.

Grant Goodman: MD/PhD student at Long School of Medicine, UT Health San Antonio. Formulated primary and secondary data gathering endpoints and greatly assisted with planning of phlebotomy sample gathering. Proposed methods to track protocol adherence and feasibility.

Emma Tao: medical student at Long School of Medicine, UT Health San Antonio. Drafted protocol section containing matrix schedule of events and determined intervals for parameter gathering.

Tarik Ehsan: medical student at Long School of Medicine, UT Health San Antonio. Contributed extensively to defining adverse events, inclusion and exclusion criteria, and developed data collection worksheets.

Samantha Lewis: PhD student at UT Health San Antonio. Statistical methods.

Gregory Murtha, MD: neurosurgery resident at UT Health San Antonio. Primary clinical liaison, gave advice for protocol’s detailing of bedside treatment administration and most viable departments to encounter acute traumatic brain injury patients. Designed non-statistical analysis guidelines and included GCS score utilization in protocol.

Alexander Papanastassiou, MD: neurosurgeon at UT Health San Antonio. Advised study coordinators on functional neurosurgery concepts central to optimal parameters of nerve stimulation.

Michael McGinity, MD: neurosurgeon at UT Health San Antonio and principal investigator. Provided overall scientific oversight and leadership for layout and content of protocol. Met frequently with students to streamline protocol and acted as final authority for conception and design of pilot trial protocol. Contact is.

## Data Availability

No datasets were generated or analysed during the current study. All relevant data from this study will be made available upon study completion.

## ABBREVIATIONS

AE: Adverse Event
ISS: Injury severity score
CFR: Code of Federal Regulations
taVNS: Transcutaneous auricular vagus nerve stimulation
CRF: Case Report Form
DSMB: Data Safety Monitoring Board
eCRF: Electronic Case Report Forms
ELISA: Enzyme-linked immunosorbent assay
GFAP: Glial Fibrillary Acidic Protein
IL-6: Interleukin 6
GCS: Glasgow coma scale
HIPAA: Health Insurance Portability and Accountability Act
IRB: Institutional Review Board
SD: Standard deviation
IQR: Interquartile range
TBI: Traumatic brain injury
PI: Principal Investigator
QA: Quality Assurance
QC: Quality Control
SAE: Serious Adverse Event
EMR: Electronic medical record
LAR: Legally Authorized Representative
SOA: Schedule of Activities
SOP: Standard Operating Procedure
UP: Unanticipated Problem

## Acknowledgements

We would like to thank the UT Health Department of Neurosurgery for providing the funding to carry out this study.

## Supporting Information

Might include checklists e.g. PRISMA-P, **SPIRIT**

## REFERENCES

1. Centers for Disease Control and Prevention. Surveillance Report of Traumatic Brain Injury-related Hospitalizations and Deaths by Age Group, Sex, and Mechanism of Injury—United States, 2016 and 2017. Centers for Disease Control and Prevention, U.S. Department of Health and Human Services; 2021. Available at: https://stacks.cdc.gov/view/cdc/111900

2. Lozano D, Gonzales-Portillo GS, Acosta S, et al. Neuroinflammatory responses to traumatic brain injury: etiology, clinical consequences, and therapeutic opportunities. Neuropsychiatr Dis Treat. 2015;11:97–106. doi:10.2147/NDT.S65815

3. Volovici V, Steyerberg EW, Cnossen MC, et al. Tackling Neuroinflammation After Traumatic Brain Injury: Complement Inhibition as a Therapy for Secondary Injury. Neurotherapeutics. 2023;20(1):284–303. doi:10.1007/s13311-022-01306-8

4. Ganau M, Syrmos N, Paris M, et al. Pathophysiology-Based Management of Secondary Injuries and Insults in TBI. Curr Neuropharmacol. 2024;22(3):413–434. doi:10.2174/1570159X15666170613083606

5. Karve IP, Taylor JM, Crack PJ. The contribution of astrocytes and microglia to traumatic brain injury. Br J Pharmacol. 2016;173(4):692–702. doi:10.1111/bph.13125

6. Loane DJ, Faden AI. Neuroprotection for traumatic brain injury: translational challenges and emerging therapeutic strategies. Trends Pharmacol Sci. 2010;31(12):596–604. doi:10.1016/j.tips.2010.09.005

7. Kelly MJ, Breathnach C, Tracey KJ, Donnelly SC. Manipulation of the inflammatory reflex as a therapeutic strategy. Cell Rep Med. 2022;3(7):100696. doi:10.1016/j.xcrm.2022.100696

8. Borovikova LV, Ivanova S, Zhang M, et al. Vagus nerve stimulation attenuates the systemic inflammatory response to endotoxin. Nature. 2000;405(6785):458–462. doi:10.1038/35013070

9. Wang H, Yu M, Ochani M, et al. Nicotinic acetylcholine receptor α7 subunit is an essential regulator of inflammation. Nature. 2003;421(6921):384–388. doi:10.1038/nature01339

10. Sun Y, Li Q, Gui H, et al. MicroRNA-124 mediates the cholinergic anti-inflammatory action through inhibiting the production of pro-inflammatory cytokines. Cell Res. 2013;23(11):1320–1332. doi:10.1038/cr.2013.116

11. Dash PK, Zhao J, Kobori N, et al. Activation of Alpha 7 Cholinergic Nicotinic Receptors Reduce Blood-Brain Barrier Permeability following Experimental Traumatic Brain Injury. J Neurosci. 2016;36(9):2809–2818. doi:10.1523/JNEUROSCI.3197-15.2016

12. Utagawa A, Truettner JS, Dietrich WD, Bramlett HM. Systemic inflammation exacerbates behavioral and histopathological consequences of isolated traumatic brain injury in rats. Exp Neurol. 2008;211(1):283–291. doi:10.1016/j.expneurol.2008.02.001

13. Lopez NE, Krzyzaniak MJ, Costantini TW, et al. Vagal nerve stimulation decreases blood-brain barrier disruption after traumatic brain injury. J Trauma Acute Care Surg. 2012;72(6):1562–1566. doi:10.1097/TA.0b013e3182569875

14. Zhou L, Lin J, Lin J, et al. Neuroprotective effects of vagus nerve stimulation on traumatic brain injury. Neural Regen Res. 2014;9(17):1585–1591. doi:10.4103/1673-5374.141783

15. Clough RW, Neese SL, Sherill LK, et al. Cortical edema in moderate fluid percussion brain injury is attenuated by vagus nerve stimulation. Neuroscience. 2007;147(2):286–293. doi:10.1016/j.neuroscience.2007.04.043

16. Smith DC, Modglin AA, Roosevelt RW, et al. Electrical stimulation of the vagus nerve enhances cognitive and motor recovery following moderate fluid percussion injury in the rat. J Neurotrauma. 2005;22(12):1485–1502. doi:10.1089/neu.2005.22.1485

17. Smith DC, Tan AA, Duke A, et al. Recovery of function after vagus nerve stimulation initiated 24 hours after fluid percussion brain injury. J Neurotrauma. 2006;23(10):1549–1560. doi:10.1089/neu.2006.23.1549

18. Tang Y, et al. Vagus Nerve Stimulation Attenuates Early Traumatic Brain Injury by Regulating the NF-κB/NLRP3 Signaling Pathway. Neurorehabil Neural Repair. 2020;34(9):831–843. doi:10.1177/1545968320948065

19. Kang J, Ren B, Wang J, Tang Y, Dong X. Vagus nerve stimulation: a promising strategy to combat pyroptosis and inflammation in traumatic brain injury through the OX-A/NLRP3/caspase-1/GSDMD signaling pathway. Eur J Med Res. 2025;30(1):586. doi:10.1186/s40001-025-02870-3

20. Zhao XP, et al. Non-invasive Vagus Nerve Stimulation Protects Against Cerebral Ischemia/Reperfusion Injury and Promotes Microglial M2 Polarization Via Interleukin-17A Inhibition. J Mol Neurosci. 2019. doi:10.1007/S12031-018-1227-7

21. Neese SL, Sherill LK, Tan AA, et al. Vagus nerve stimulation may protect GABAergic neurons following traumatic brain injury in rats: An immunocytochemical study. Brain Res. 2007;1128:157–163. doi:10.1016/j.brainres.2006.09.073

22. Huguenard AL, Tan G, Rivet DJ, et al. Auricular vagus nerve stimulation for mitigation of inflammation and vasospasm in subarachnoid hemorrhage: a single-institution randomized controlled trial. J Neurosurg. 2025;142(6):1720–1731. doi:10.3171/2024.10.JNS241643

23. Eldridge SM, Chan CL, Campbell MJ, Bond CM, Hopewell S, Thabane L, et al. CONSORT 2010 statement: extension to randomised pilot and feasibility trials. BMJ. 2016;355:i5239. doi:10.1136/bmj.i5239

24. Chan A-W, Tetzlaff JM, Altman DG, Laupacis A, Gøtzsche PC, Krleža-Jerić K, et al. SPIRIT 2013 statement: defining standard protocol items for clinical trials. Ann Intern Med. 2013;158(3):200–7. doi:10.7326/0003-4819-158-3-201302050-00583

25. Chan A-W, Boutron I, Hopewell S, Moher D, Schulz KF, Collins GS, et al. SPIRIT 2025 statement: updated guideline for protocols of randomised trials. Lancet. 2025;405:e19–e27. doi:10.1016/S0140-6736(25)00770-6 (simultaneously published: BMJ. 2025;389:e081477, doi:10.1136/bmj-2024-081477; PLoS Med. 2025;22(4):e1004589, doi:10.1371/journal.pmed.1004589)

26. Wilson JTL, Pettigrew LEL, Teasdale GM. Structured interviews for the Glasgow Outcome Scale and the Extended Glasgow Outcome Scale: guidelines for their use. J Neurotrauma. 1998;15(8):573–85. doi:10.1089/neu.1998.15.573

27. Kim AY, Marduy A, de Melo PS, Gianlorenco AC, Kim CK, Choi H, et al. Safety of transcutaneous auricular vagus nerve stimulation (taVNS): a systematic review and meta-analysis. Sci Rep. 2022;12:22055. doi:10.1038/s41598-022-25864-1

28. Badran BW, Mithoefer OJ, Summer CE, LaBate NT, Glusman CE, Badran AW, et al. Short trains of transcutaneous auricular vagus nerve stimulation (taVNS) have parameter-specific effects on heart rate. Brain Stimul. 2018;11(4):699–708. doi:10.1016/j.brs.2018.04.004

29. Peuker ET, Filler TJ. The nerve supply of the human auricle. Clin Anat. 2002;15(1):35–7. doi:10.1002/ca.1089

30. Carney N, Totten AM, O’Reilly C, Ullman JS, Hawryluk GWJ, Bell MJ, et al. Guidelines for the management of severe traumatic brain injury, fourth edition. Neurosurgery. 2017;80(1):6–15. doi:10.1227/NEU.0000000000001432

31. Edwards P, Arango M, Balica L, Cottingham R, El-Sayed H, Farrell B, et al. Final results of MRC CRASH, a randomised placebo-controlled trial of intravenous corticosteroid in adults with head injury — outcomes at 6 months. Lancet. 2005;365(9475):1957–9. doi:10.1016/S0140-6736(05)66552-X

32. Teasdale G, Jennett B. Assessment of coma and impaired consciousness: a practical scale. Lancet. 1974;2(7872):81–4. doi:10.1016/S0140-6736(74)91639-0

33. Harris PA, Taylor R, Thielke R, Payne J, Gonzalez N, Conde JG. Research electronic data capture (REDCap) — a metadata-driven methodology and workflow process for providing translational research informatics support. J Biomed Inform. 2009;42(2):377–81. doi:10.1016/j.jbi.2008.08.010

34. Harris PA, Taylor R, Minor BL, Elliott V, Fernandez M, O’Neal L, et al. The REDCap consortium: building an international community of software platform partners. J Biomed Inform. 2019;95:103208. doi:10.1016/j.jbi.2019.103208

35. Standards for Privacy of Individually Identifiable Health Information, 45 C.F.R. §§160, 164 (2013).

36. R Core Team. R: a language and environment for statistical computing. Vienna: R Foundation for Statistical Computing; 2023. Available: https://www.R-project.org/

37. IBM Corp. IBM SPSS Statistics for Windows, version 29.0.2. Armonk (NY): IBM Corp; 2023.

38. Ooi SZY, Spencer RJ, Hodgson M, Mehta S, Phillips NL, Preest G, et al. Interleukin-6 as a prognostic biomarker of clinical outcomes after traumatic brain injury: a systematic review. Neurosurg Rev. 2022;45(4):3035–54. doi:10.1007/s10143-022-01827-y

39. Korley FK, Jain S, Sun X, Puccio AM, Yue JK, Gardner RC, et al. Prognostic value of day-of-injury plasma GFAP and UCH-L1 concentrations for predicting functional recovery after traumatic brain injury in patients from the US TRACK-TBI cohort: an observational cohort study. Lancet Neurol. 2022;21(9):803–13. doi:10.1016/S1474-4422(22)00256-3

40. Baker SP, O’Neill B, Haddon W Jr, Long WB. The Injury Severity Score: a method for describing patients with multiple injuries and evaluating emergency care. J Trauma. 1974;14(3):187–96. doi:10.1097/00005373-197403000-00001

41. Protection of Human Subjects, 45 C.F.R. §46 (2018). General requirements for informed consent, 45 C.F.R. §46.116. Available: https://www.ecfr.gov/current/title-45/subtitle-A/subchapter-A/part-46

42. Appelbaum PS, Grisso T. Assessing patients’ capacities to consent to treatment. N Engl J Med. 1988;319(25):1635–8. doi:10.1056/NEJM198812223192504

43. Bari BA, Beach SR. Evaluating capacity: Appelbaum’s framework interpreted diagrammatically. J Acad Consult Liaison Psychiatry. 2024;65(1):120–121. doi:10.1016/j.jaclp.2023.09.007

44. Tex. Health & Safety Code Ann. §313.004 (Consent to Medical Treatment Act); Tex. Health & Safety Code Ann. §241.

